# Individualized skeletal metabolic heterogeneity on preoperative ¹⁸F-FDG PET/CT and survival after resection of non-small-cell lung cancer

**DOI:** 10.64898/2026.12.16.26370696

**Authors:** Jiaqi Qin, Yan Zhang, Liyang Wang, Zhiting He, Siqi Hou, Yumei Chen, Tao Sun

**Affiliations:** Paul C. Lauterbur Research Center for Biomedical Imaging, Shenzhen Institute of Advanced Technology, Chinese Academy of Sciences, Shenzhen, China; Department of Mathematics, College of Sciences, Northeastern University, Shenyang, Liaoning, China; Department of Nuclear Medicine, Renji Hospital, School of Medicine, Shanghai Jiao Tong University, Shanghai, China

**Keywords:** Non–small cell lung cancer, ^18^F-FDG PET/CT, Metabolic network, Prognostic stratification, Overall survival

## Abstract

**Background:** Prognostic assessment after resection of non–small cell lung cancer (NSCLC) remains largely tumor centered and may not capture systemic metabolic alterations. We developed and externally validated an individualized skeletal metabolic network derived from pretreatment ^18^F-FDG PET/CT and evaluated whether the resulting marker provided prognostic information complementary to established clinical-pathological factors.

**Methods:** This retrospective multicenter study included a development cohort and an independent external validation cohort. Fourteen skeletal regions were segmented on CT, and PET uptake was normalized to the aortic blood pool. Jensen–Shannon distances between regional voxel-wise uptake distributions were used to construct individualized skeletal metabolic networks comprising 91 candidate edges. Four network features were selected and integrated into a NetScore. Internal performance was evaluated using repeated nested cross-validation, with feature selection and model tuning performed within the training folds. A clinical-pathological Cox model included age, sex, tumor SUVmax, pathological stages; the combined model additionally incorporated NetScore. Discrimination was assessed using the concordance index (C-index) and time-dependent area under the curve (AUC), with prognostic stratification assessed.

**Findings:** The analysis included 149 patients in the development cohort and 71 in the external validation cohort, with 50 and 15 deaths, respectively, during the 6-year analysis window. In the development cohort, higher NetScore was associated with poorer overall survival after adjustment for age, sex, tumor SUVmax, and pathological T and N stages (HR per 1-SD increase, 1.62; 95% CI, 1.22–2.14; P < 0.001). In repeated nested cross-validation, the C-index increased from 0.684 (95% CI, 0.611–0.752) for the clinical-pathological model to 0.730 (95% CI, 0.654–0.797) for the combined model (paired ΔC-index, 0.046; 95% CI, 0.003–0.087). In external validation, the corresponding C-indices were 0.701 (95% CI, 0.588–0.814) and 0.759 (95% CI, 0.641–0.872), with a paired ΔC-index of 0.058 (95% CI, −0.023 to 0.143). At 3 years, the time-dependent AUC increased from 0.763 to 0.826. Development-derived risk thresholds significantly stratified overall survival in the external cohort using both binary (log-rank P = 0.021) and three-tier classifications (global log-rank P = 0.015), with poorer survival primarily observed in the high-risk group.

**Interpretation:** An individualized skeletal metabolic NetScore derived from pretreatment ^18^F-FDG PET/CT was associated with overall survival and improved internally validated discrimination when added to clinical-pathological factors. External validation showed higher discrimination with the combined model, although the incremental estimate remained imprecise, supporting further evaluation of skeletal metabolic network analysis as a complementary prognostic biomarker in resected NSCLC.

**RESEARCH IN CONTEXT:** Evidence before this study: Before this study, we searched PubMed from inception to 2026/12/9 for studies evaluating the prognostic value of 18F-FDG PET/CT in non-small-cell lung cancer (NSCLC), using combinations of the terms “NSCLC”, “18F-FDG PET/CT”, “prognosis”, “overall survival”, “bone”, “skeletal metabolism”, and “metabolic network”. We included clinical studies and systematic reviews investigating PET-derived prognostic markers or metabolic network approaches in NSCLC. Previous studies and meta-analyses have demonstrated associations between conventional tumor metabolic parameters, including SUVmax, metabolic tumor volume, and total lesion glycolysis, and survival after NSCLC resection. More recently, a retrospective study of 34 patients with unresectable stage IIIB NSCLC reported prognostic associations of pretreatment skeletal FDG metabolic networks. A separate multicohort study reported prognostic associations of whole-body organ metabolic dyscoordination in NSCLC. However, evidence remains limited regarding the prognostic value of individualized inter-regional skeletal metabolic distributions in patients undergoing surgical resection. Available network-based clinical evidence is observational, and no pooled estimate was available for this specific approach.

Added value of this study: In this retrospective multicenter study of 220 patients with resected NSCLC, we developed an individualized skeletal metabolic network using pairwise Jensen–Shannon distances between voxel-wise FDG uptake distributions across 14 skeletal regions. A NetScore derived from four selected network features was independently associated with overall survival after adjustment for clinical and tumor-related factors. Adding NetScore improved the C-index from 0·684 to 0·730 in repeated nested cross-validation. In the independent external validation cohort, the C-index increased from 0·701 to 0·759, although the confidence interval for the incremental improvement included zero. This approach provides a patient-specific representation of skeletal metabolic heterogeneity and evaluates its complementary prognostic value beyond conventional clinical-pathological and tumor PET measures.

Implications of all the available evidence: Individualized skeletal metabolic network analysis might provide complementary information for postoperative prognostic assessment in NSCLC beyond conventional tumor-centered PET measurements. The findings support further investigation of systemic skeletal metabolic heterogeneity as a potential imaging biomarker. However, the imprecise incremental discrimination in external validation and differences in calibration between cohorts highlight the need for larger prospective multicenter studies with harmonized imaging protocols and independent validation before clinical implementation.

## INTRODUCTION

Lung cancer remains the leading cause of cancer-related mortality worldwide, with non-small cell lung cancer (NSCLC) accounting for approximately 85% of cases [1]. Surgical resection is the standard curative treatment for patients with early-stage or resectable NSCLC. However, postoperative outcomes vary considerably, and prognosis cannot be fully explained by conventional clinicopathological factors alone. Patients with similar TNM stages and treatment regimens may experience substantially different survival outcomes [2–4]. These differences highlight the need for additional non-invasive biomarkers to complement conventional prognostic assessment [4].

^18^F-FDG PET/CT is widely used in the clinical management of NSCLC and provides quantitative information on glucose metabolism. Conventional PET-derived parameters, including SUVmax and metabolic tumor volume, have demonstrated prognostic value in patients undergoing surgical resection [5–7]. However, these measures primarily characterize the metabolic activity of the primary tumor and may not fully reflect systemic metabolic alterations associated with tumor progression and tumor–host interactions [8,9].

Emerging evidence suggests that NSCLC is accompanied by systemic metabolic alterations involving immune dysregulation, chronic inflammation, and changes in hematopoietic activity [10]. The skeletal system, particularly the bone marrow, plays an important role in hematopoiesis, immune regulation, and systemic metabolism [11–14]. Increased bone marrow FDG uptake has been associated with systemic inflammation and adverse outcomes in patients with NSCLC and other malignancies [15–18]. Nevertheless, conventional assessments have largely focused on uptake intensity in individual skeletal regions. Such measurements may not capture differences in metabolic uptake distributions across multiple skeletal regions. Characterizing inter-regional skeletal metabolic heterogeneity may therefore provide complementary information about the systemic metabolic state of patients with NSCLC.

Network-based approaches provide a framework for characterizing relationships among multiple anatomical regions rather than evaluating each region independently. PET-based metabolic network analysis has been increasingly explored to investigate inter-regional metabolic patterns in different diseases [9,19-21]. Information-theoretic measures, including Kullback–Leibler and Jensen–Shannon (JS) divergences, offer a means of quantifying differences between probability distributions and have been applied to characterize regional tracer distributions, particularly in brain imaging [22,23]. Recent studies have also demonstrated the potential of skeletal metabolic network analysis using PET imaging, including its prognostic relevance in lung cancer [24,25]. Building on these developments, further investigation is warranted into individualized approaches that quantify inter-regional differences in skeletal metabolic distributions and evaluate their prognostic relevance in independent patient cohorts. In particular, pairwise differences between voxel-wise uptake distributions may provide a complementary representation of skeletal metabolic heterogeneity beyond regional uptake measurements alone.

In this study, we developed an individualized skeletal metabolic network framework using pretreatment ^18^F-FDG PET/CT in patients with resectable NSCLC (Figure 1). Fourteen skeletal regions were represented as network nodes, and pairwise JS distances between their voxel-wise, standardized uptake value ratio (SUVR) distributions were used to define network edges. Unlike measures of regional uptake intensity or correlation-based connectivity, these edges quantify the distributional dissimilarity between two skeletal regions within each individual patient. We subsequently investigated whether a score derived from selected network features (NetScore) was associated with overall survival (OS) and provided prognostic information complementary to clinical and tumor PET parameters. The study also evaluated the performance of the derived model in an independent external validation cohort.

**Figure 1.**
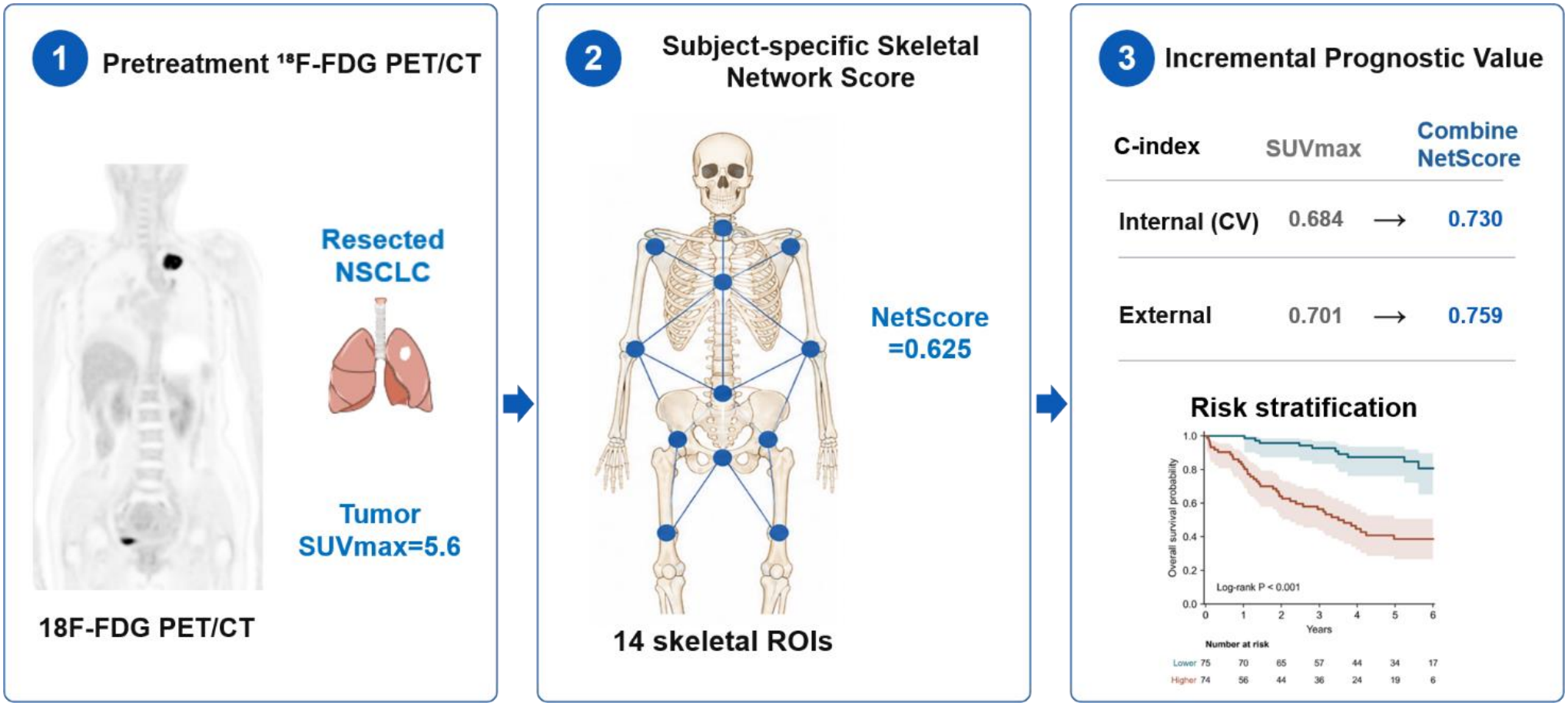
Overview of the individualized skeletal metabolic network approach for prognostic assessment in resected NSCLC. (1) Pretreatment ^18^F-FDG PET/CT was used to quantify tumor metabolic activity and skeletal FDG uptake. (2) An individualized skeletal metabolic network was constructed from 14 skeletal regions of interest, and selected network features were integrated into patient-specific NetScore. (3) Adding NetScore to the clinical-pathological model improved the C-index in internal cross- and external validation. Development-derived risk stratification also identified patients with different overall survival outcomes.

## MATERIALS AND METHODS

### Patient Cohort

This retrospective multicenter study included patients with pathologically confirmed NSCLC who underwent pretreatment ^18^F-FDG PET/CT before curative-intent surgical resection. The study consisted of a development cohort for model development and internal validation and an independent external cohort for validation. The development cohort was obtained from the publicly available NSCLC Radiogenomics dataset in The Cancer Imaging Archive (TCIA) [26], whereas the external validation cohort was collected from Shanghai Renji Hospital. The study was approved by the institutional review board of Shanghai Renji Hospital (KY2020-191), and the requirement for written informed consent was waived because of the retrospective design.

The patient selection process is illustrated in Figure 2. Eligible patients had pathologically confirmed NSCLC, underwent pretreatment ^18^F-FDG PET/CT before curative-intent surgical resection, and had available clinical, pathological, and postoperative survival data. Patients were excluded if they had incomplete imaging, missing required clinical information, uncertain distant metastatic status, failed skeletal segmentation, no subsequent tumor resection, unavailable postoperative survival follow-up, or imaging evidence of skeletal metastases or other major skeletal abnormalities likely to substantially affect skeletal FDG uptake.

**Figure 2.**
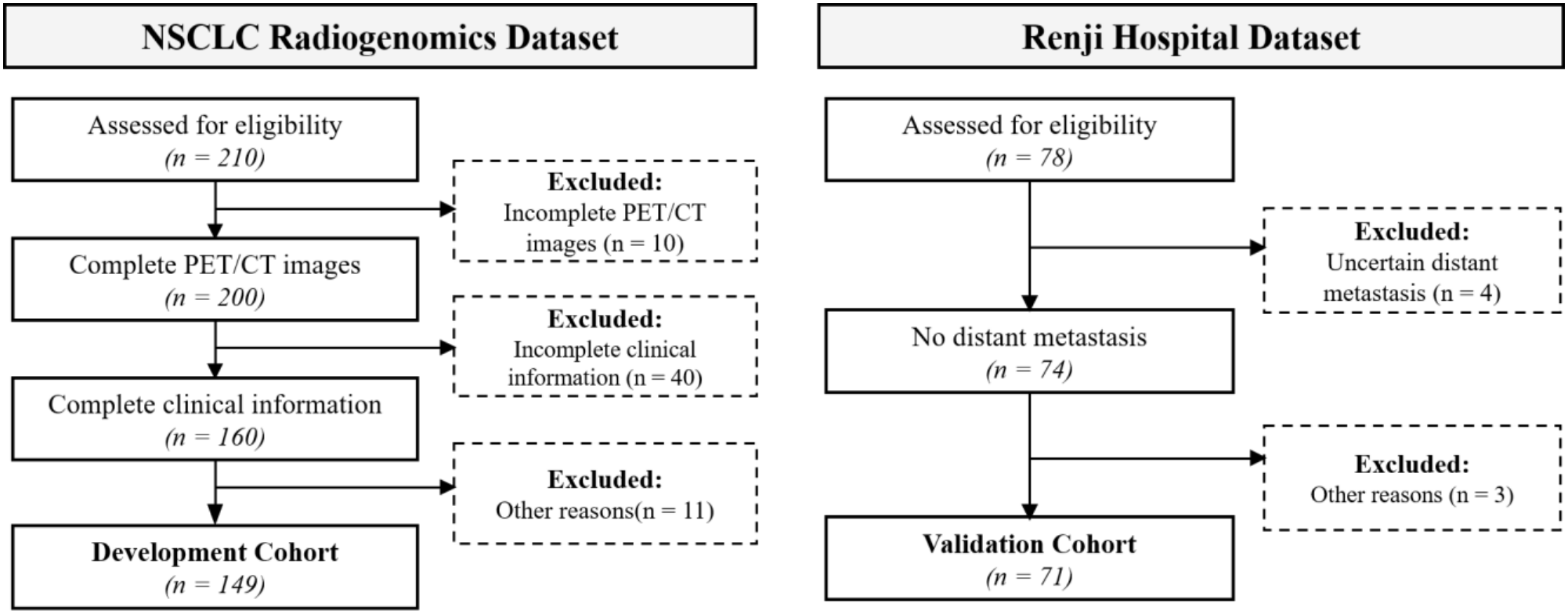
Flowchart of patient selection. The final development and external validation cohorts included 149 and 71 patients, respectively.

Overall survival (OS) was defined as the time from surgical resection to death from any cause. Follow-up was administratively censored at 6 years (2,190 days). Patients with observed follow-up exceeding range remained in the analysis and were censored at 2,190 days if death had not occurred before that time.

### Image Acquisition

PET/CT examinations in the development cohort followed previously described protocols [26]. Patients underwent fasting pretreatment ^18^F-FDG PET/CT before surgical resection. Scans were acquired using GE Discovery PET/CT systems at Stanford University Medical Center and the Palo Alto Veterans Affairs Health Care System. PET acquisition generally covered the base of the skull to the mid-thigh, and images were reconstructed using CT-based attenuation correction and iterative ordered-subsets expectation maximization (OSEM) reconstruction.

For the external validation cohort, PET/CT examinations were performed according to the routine clinical protocols of Shanghai Renji Hospital using either a uMI 780 PET/CT scanner, a uEXPLORER total-body PET/CT scanner (United Imaging Healthcare, Shanghai, China), or a Siemens mCT scanner (Siemens Healthineers, Erlangen, Germany). Patients fasted for at least 6 h before imaging. For the uMI 780 protocol, PET images were reconstructed using point-spread-function and time-of-flight OSEM (PSF+TOF-OSEM), with a 192 × 192 matrix and voxel size of 3.125 × 3.125 × 2.68 mm³. For the uEXPLORER protocol, PET images were reconstructed using PSF+TOF-OSEM, with a 192 × 192 matrix and voxel size of 3.125 × 3.125 × 2.866 mm³. For the Siemens mCT protocol, PET images were reconstructed using TrueX-OSEM with a 200 × 200 matrix and voxel size of 4.07 × 4.07 × 3.00 mm³. All PET images were converted to standardized uptake values (SUVs).

### Bone and Tumor Segmentations

Skeletal segmentation was performed automatically on CT images using TotalSegmentator (version 2.13.0), a deep learning–based framework for anatomic segmentation [27]. Fourteen anatomically defined skeletal regions of interest (ROIs) were generated by merging adjacent skeletal structures, including sacrum, hip, lumbar spine, thoracic spine, cervical spine, left and right humeri, left and right scapulae, left and right clavicles, left and right femora, and sternum. The ribs were excluded because of their susceptibility to respiratory motion and associated PET/CT misregistration, whereas the skull and distal lower-extremity bones were excluded because complete anatomic coverage was not consistently available across scans. All segmentations were visually reviewed by experienced investigators to ensure anatomical accuracy.

The segmented skeletal ROIs were projected onto the corresponding PET images. Voxel-wise SUV values were extracted from each skeletal ROI to generate regional metabolic distributions and normalized to the mean SUV of the descending aortic blood pool [*28,29*]:

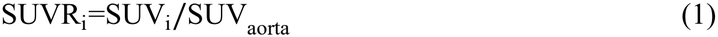

where SUV_i_ denotes the uptake value at the i-th voxel and SUV_aorta_ represents the mean uptake value of the descending aortic blood pool. Mean skeletal SUVR was calculated as the mean voxel-wise SUVR across all included skeletal regions.

Primary tumors were automatically segmented on the PET images using the LION framework [30], with manual correction performed by experienced nuclear medicine physicians. Tumor SUVmax was subsequently extracted as the main tumor metabolic parameter [31].

### Bone Metabolic Network Construction

An individualized skeletal metabolic network was constructed for each patient using the 14 ROIs as nodes. Network edges were calculated as follows: for each skeletal ROI, voxel-wise SUVR values were represented as a probability distribution using 50 equally spaced bins. The same bin edges were used for the two regional distributions entering each pairwise JS-distance calculation.

Let P_i_ and P_j_ denote the voxel-wise distributions of skeletal regions i and j, respectively. The JS divergence [32] between the two distributions was calculated as:

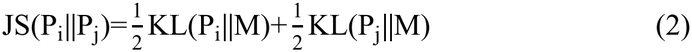

where

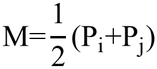

and KL(⋅) denotes the Kullback–Leibler divergence. The JS distance [33] was then defined as:

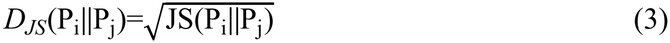

Pairwise JS distances were used as network edge features to quantify the dissimilarity between voxel-wise metabolic uptake distributions of two skeletal regions. Smaller values indicate greater similarity between the voxel-wise uptake distributions of two skeletal regions, whereas larger values indicate greater dissimilarity. With 14 skeletal nodes, each patient yielded 91 unique pairwise skeletal metabolic network edges. These 91 edges constituted the complete candidate feature set for subsequent feature selection.

### Feature Selection, NetScore Construction, and Internal Validation

Feature selection and hyperparameter optimization were performed using ElasticNet Cox regression within a nested cross-validation framework. The outer procedure consisted of five-fold event-stratified cross-validation repeated 10 times, while three-fold inner cross-validation was used for feature selection and hyperparameter tuning. Within each outer-training fold, the four most consistently selected features were retained from the 91 candidate network edges based on their selection frequencies. All preprocessing, feature selection, and parameter estimation were performed using training data only.

The four selected features were standardized using training-derived means and standard deviations. A weighted approach was used to construct NetScore:

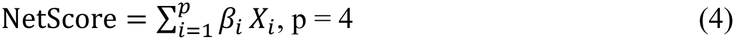

where β_i_ represents the corresponding coefficient and X_i_ denotes the corresponding standardized skeletal network feature. Thus, NetScore summarizes a weighted pattern of inter-regional skeletal metabolic dissimilarity associated with survival risk. For subsequent Cox regression analyses, NetScore was standardized to mean 0 and SD 1 using parameters derived from the development data, and hazard ratios were reported per 1-SD increase.

Within each outer fold, the NetScore and prognostic models were fitted using the complete outer-training data and evaluated in the held-out test fold. The clinical-pathological Cox model included age, sex, tumor SUVmax, pathological T stage (T1–T2 vs. T3–T4), and pathological N stage (N0–N1 vs. N2–N3). Age and SUVmax were modeled as continuous variables, whereas sex and pathological stages were binary covariates. The combined model additionally incorporated NetScore. The same outer splits were used for both models. Discrimination was assessed using Harrell’s C-index, and incremental performance was quantified by the paired difference in C-index.

Following internal validation, the same feature-selection and model-development procedure was applied to the complete development cohort. The final four features, direction weights, standardization parameters, and model coefficients were then fixed for external validation.

### External Validation

The external validation cohort was not used for feature selection, hyperparameter tuning, coefficient estimation, or determination of risk thresholds. The four network features, preprocessing parameters, NetScore coefficients, and final prognostic models derived from the development cohort were applied unchanged to the external cohort.

Model discrimination was assessed using Harrell’s C-index and time-dependent AUCs at 1, 3, and 5 years. Incremental discrimination was quantified by the paired difference in C-index between the combined and clinical-pathological models, with 95% confidence intervals estimated using bootstrap resampling. Calibration of the combined model was evaluated by comparing predicted and observed survival probabilities, with 3-year survival used as the primary calibration time point.

The association of NetScore with overall survival in the external cohort was additionally examined using Cox regression, and a likelihood-ratio test compared nested clinical-pathological models with and without NetScore. These association analyses were performed separately from evaluation of the frozen prediction models.

### Statistical Analysis

Continuous variables were summarized as mean ± standard deviation or median (interquartile range), as appropriate, and categorical variables as frequencies and percentages. Between-cohort differences in age were assessed using Welch’s t-test, whereas tumor SUVmax and observed follow-up duration were compared using the Mann–Whitney U test. Fisher’s exact test was used to compare categorical variables, including sex, pathological T and N stages, and death status.

All survival analyses were restricted to the prespecified 6-year follow-up window using administrative censoring at 2,190 days. Patients with follow-up extending beyond were retained in the analysis rather than excluded. Associations with OS were evaluated using Cox proportional hazards regression, with hazard ratios (HRs) and 95% confidence intervals (CIs) reported. The proportional hazards assumption was evaluated using Schoenfeld residuals. Model discrimination was assessed using Harrell’s C-index and time-dependent AUC. Calibration was evaluated using calibration slope and comparison of predicted with observed survival probabilities. Nested-model improvement was evaluated using likelihood-ratio tests where appropriate.

All feature-selection procedures and comparisons of alternative modeling strategies were confined to the development cohort. The external validation cohort was evaluated only after the complete analysis pipeline and final model had been fixed. All statistical tests were two-sided, with P < 0.05 considered statistically significant. Analyses were performed using Python with the lifelines, scikit-survival, and scikit-learn packages.

## RESULTS

### Patient Characteristics

The postoperative analysis included 149 patients in the development cohort and 71 in the external validation cohort, with follow-up administratively censored at 2,190 days. By that cutoff, 50 deaths (33.6%) had occurred in the development cohort and 15 (21.1%) in the external validation cohort. Table 1 summarizes the baseline demographic, pathological, and imaging characteristics. Patients in the external validation cohort were younger than those in the development cohort (mean ± SD, 63.3 ± 9.3 vs 68.9 ± 8.9 years, P < 0.001). They also had higher tumor SUVmax (median [IQR], 9.89 [7.54–17.85] vs 3.75 [2.03–5.86], P < 0.001). Pathological N-stage distributions differed between cohorts (P < 0.001), with pN2 or pN3 recorded in 35.2% of external validation patients and 11.4% of development patients. Between-cohort differences were not statistically significant for sex (P = 0.158) or pathological T-stage distribution (P = 0.697).

**Table 1.** Baseline demographic and clinical characteristics.

| **Variables** | **Total (n=220)** | **Development Cohort (n=149)** | **Validation Cohort (n=71)** | **P value** |
|---|---|---|---|---|
| Age, years | 67.1 ± 9.4 | 68.9 ± 8.9 | 63.3 ± 9.3 | <0.001 |
| Sex, n (%) |  |  |  | 0.158 |
| Male | 154 (70.0%) | 109 (73.2%) | 45 (63.4%) |  |
| Female | 66 (30.0%) | 40 (26.8%) | 26 (36.6%) |  |
| Smoking history, n (%) |  |  |  | — |
| Yes | — | — | 20 (28.2%) |  |
| No | — | — | 51 (71.8%) |  |
| Pathological T stage, n (%) |  |  |  | 0.697 |
| 1, 2 | 184 (83.6%) | 126 (84.6%) | 58 (81.7%) |  |
| 3, 4 | 36 (16.4%) | 23 (15.4%) | 13 (18.3%) |  |
| Pathological N stage, n (%) |  |  |  | <0.001 |
| <2 | 178 (80.9%) | 132 (88.6%) | 46 (64.8%) |  |
| ≥2 | 42 (19.1%) | 17 (11.4%) | 25 (35.2%) |  |
| Tumor SUVmax | 5.32 (2.62–9.49) | 3.75 (2.03–5.86) | 9.89 (7.54–17.85) | <0.001 |
| Observed follow-up, months | 47.7 (27.2–64.3) | 45.3 (22.4–64.9) | 51.0 (40.1–61.6) | 0.173 |
| Deaths by day 2,190, n (%) | 65 (29.5%) | 50 (33.6%) | 15 (21.1%) | 0.082 |

\*Age is reported as mean ± SD. SUVmax and observed follow-up are reported as median (IQR). Follow-up was administratively censored at 2,190 days. P values are from Welch’s t-test for age, the Mann–Whitney U test for SUVmax and follow-up, and Fisher’s exact test for categorical variables.

### Selected Features and Derived NetScore

Feature selection from the 91 candidate skeletal network edges identified four features for construction of the final NetScore: right humerus–left scapula, thoracic spine–left femur, lumbar spine–left humerus, and sacrum–left scapula. Their selection frequencies are 82%, 80%, 76%, and 72%, respectively, indicating relatively consistent selection across cross-validation runs.

The median standardized NetScore was −0.004 (IQR, −0.693 to 0.684) in the development cohort and 0.271 (IQR, −0.936 to 0.850) in the external validation cohort. NetScore showed weak correlations with tumor SUVmax in both cohorts (Pearson’s r = 0.154, P = 0.061 in development and r = 0.055, P = 0.651 in external validation). The Spearman correlations with pathological T and N stages were −0.033 (P = 0.687) and 0.144 (P = 0.080) in development, and −0.129 (P = 0.284) and −0.047 (P = 0.697) in external validation, respectively.

In the development cohort, higher NetScore was associated with shorter overall survival (OS) in univariable analysis (HR per 1-SD increase, 1.53, 95% CI 1.17–2.00, P = 0.002). The association persisted after adjustment for age, sex, tumor SUVmax, and pathological T and N stages (adjusted HR, 1.62, 95% CI 1.22–2.14, P < 0.001). Figure 3 illustrates how the four skeletal network edges contributed to the NetScore in two patients from the external validation cohort. The patients had similar tumor SUVmax values and different NetScores. The bar plots show the direction and magnitude of each edge’s contribution to the standardized score.

**Figure 3.**
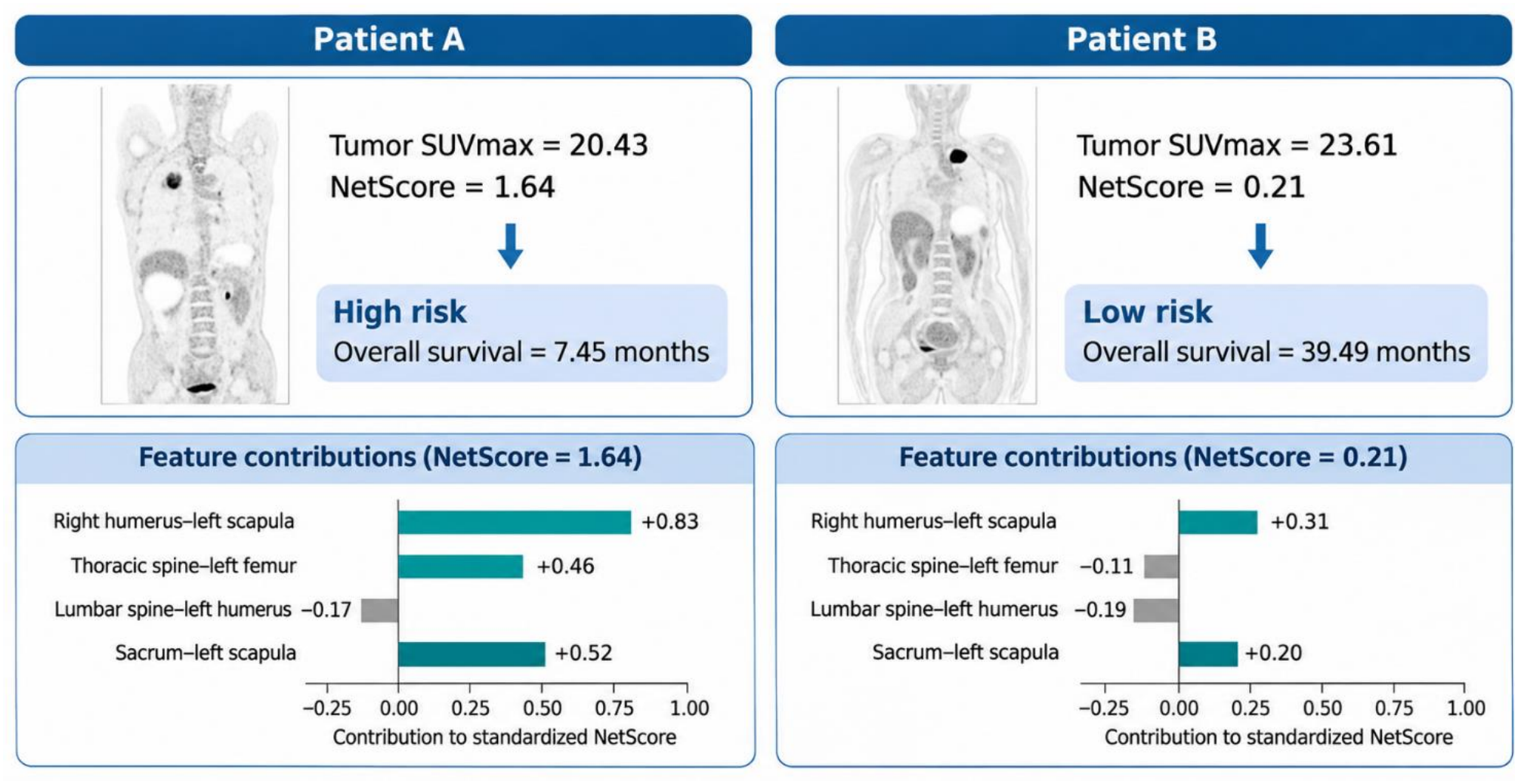
Patient-specific contributions to the skeletal NetScore. (A) Patient A had a tumor SUVmax of 20.43 and a NetScore of 1.64, with an overall survival of 7.45 months. (B) Patient B had a tumor SUVmax of 23.61 and a NetScore of 0.21, with an overall survival of 39.49 months. The bar plots show the signed contributions of the four selected skeletal network features. High- and low-risk classifications were determined using the development-derived median cutoff of the combined-model prognostic index rather than NetScore alone.

### Incremental Prognostic Value of the Skeletal NetScore

Repeated nested cross-validation was used to evaluate the complete model-development procedure, including feature selection. As in Table 2, the clinical-pathological model incorporating age, sex, tumor SUVmax, pathological T stage, and N stage achieved an internally validated C-index of 0.684 (95% CI, 0.611–0.752). Addition of NetScore resulted in a C-index of 0.730 (95% CI, 0.654–0.797), corresponding to a paired ΔC-index of +0.046 (95% CI, 0.003 to 0.087).

**Table 2.**
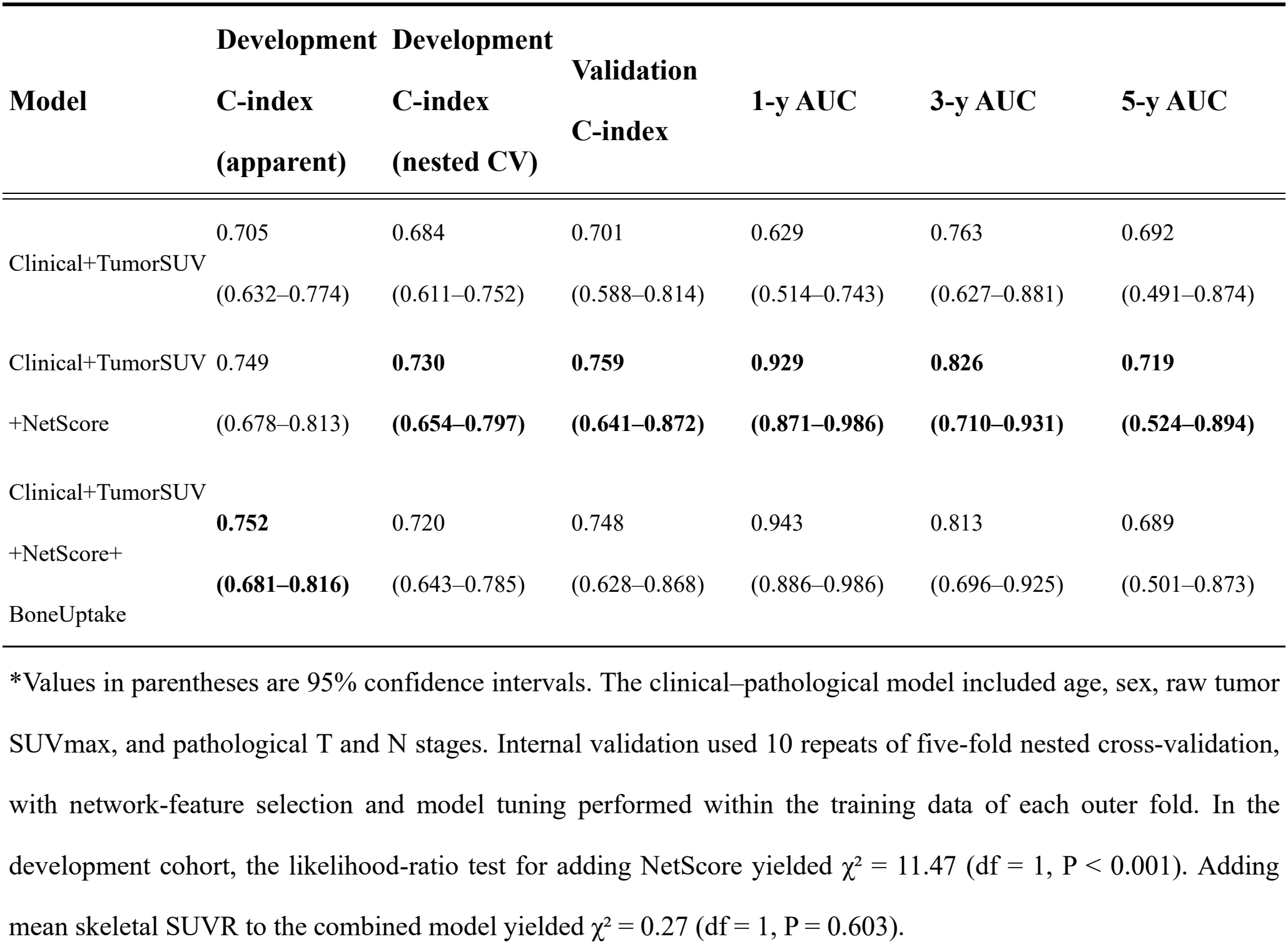
Prognostic performance of the conventional and combined models.

| **Model** | **Development C-index (apparent)** | **Development C-index (nested CV)** | **Validation C-index** | **1-y AUC** | **3-y AUC** | **5-y AUC** |
|---|---|---|---|---|---|---|
| Clinical+TumorSUV | 0.705 (0.632–0.774) | 0.684 (0.611–0.752) | 0.701 (0.588–0.814) | 0.629 (0.514–0.743) | 0.763 (0.627–0.881) | 0.692 (0.491–0.874) |
| Clinical+TumorSUV +NetScore | 0.749 (0.678–0.813) | **0.730 (0.654–0.797)** | **0.759 (0.641–0.872)** | **0.929 (0.871–0.986)** | **0.826 (0.710–0.931)** | **0.719 (0.524–0.894)** |
| Clinical+TumorSUV +NetScore+ BoneUptake | **0.752 (0.681–0.816)** | 0.720 (0.643–0.785) | 0.748 (0.628–0.868) | 0.943 (0.886–0.986) | 0.813 (0.696–0.925) | 0.689 (0.501–0.873) |

\*Values in parentheses are 95% confidence intervals. The clinical–pathological model included age, sex, raw tumor SUVmax, and pathological T and N stages. Internal validation used 10 repeats of five-fold nested cross-validation, with network-feature selection and model tuning performed within the training data of each outer fold. In the development cohort, the likelihood-ratio test for adding NetScore yielded χ<sup>2</sup> = 11.47 (df = 1, P < 0.001). Adding mean skeletal SUVR to the combined model yielded χ<sup>2</sup> = 0.27 (df = 1, P = 0.603).

When the development-derived models were applied unchanged to the external validation cohort, the clinical-pathological model achieved a C-index of 0.701 (95% CI, 0.588–0.814), compared with 0.759 (95% CI, 0.641–0.872) for the combined model. The paired ΔC-index was +0.058 (95% CI, −0.023 to 0.143).

At 1, 3, and 5 years, the time-dependent AUCs were 0.629, 0.763, and 0.692, respectively, for the clinical-pathological model and 0.929, 0.826, and 0.719 for the combined model. The corresponding numbers of observed deaths by these time points were 1, 11, and 15, respectively. Because of the limited number of early events, the 1-year AUC should be interpreted cautiously. Mean predicted 3-year survival was 64.7% with the combined model and 61.3% with the clinical–pathological model, compared with an observed estimate of 84.5%. The combined model’s overall calibration slope was 0.84 (95% CI, 0.26–1.41).

In the external validation cohort, the adjusted HR per 1-SD increase in NetScore was 1.41 (95% CI, 0.92–2.16; P = 0.111). The likelihood-ratio test comparing the clinical-pathological Cox models with and without NetScore yielded χ² = 2.56 (df = 1; P = 0.110). These association analyses were performed separately from the evaluation of frozen development-derived model predictions.

To determine whether NetScore primarily reflected overall skeletal FDG uptake, mean skeletal SUVR was added to the combined model. Adding mean skeletal SUVR changed the internal cross-validated C-index from 0.730 to 0.720 (paired ΔC-index, −0.010, 95% CI, −0.023 to 0.001) and the external C-index from 0.759 to 0.748 (paired ΔC-index, −0.011, 95% CI, −0.031 to 0.007). The development-cohort likelihood-ratio test yielded P = 0.603.

### Risk Stratification

Using the median combined-model prognostic index derived from the development cohort, patients were classified into low- and high-risk groups (Figure 4). In the development cohort, the high-risk group showed poorer OS compared with the low-risk group (HR, 5.75, 95% CI, 2.87–11.52, log-rank P < 0.001). The corresponding 3-year OS rates were 56.4% and 92.6%, respectively. Application of the same development-derived cutoff to the external cohort resulted in 3-year OS rates of 100.0% and 76.6% in the low- and high-risk groups, respectively (log-rank P = 0.021).

**Figure 4.**
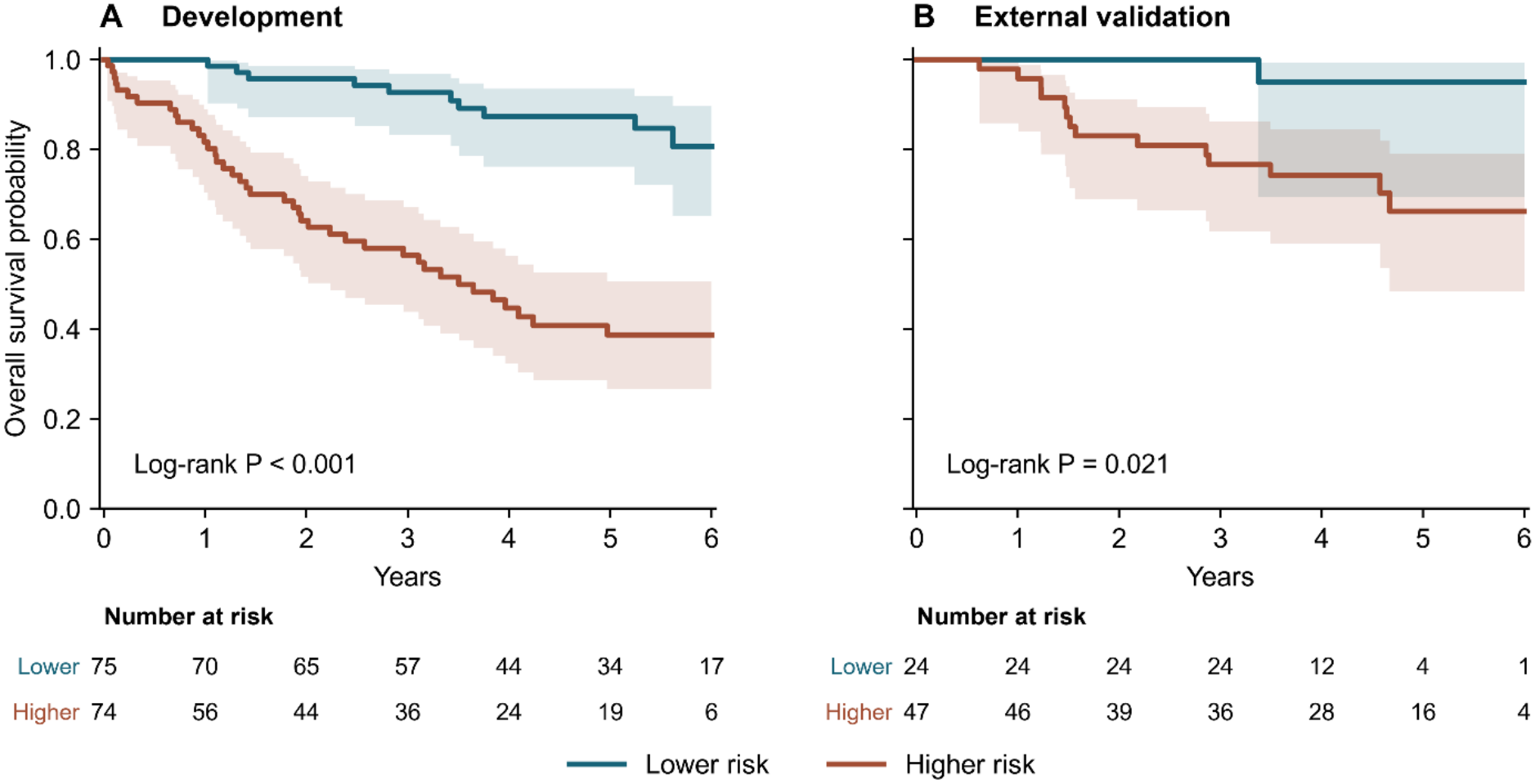
Kaplan–Meier curves for overall survival according to binary risk stratification based on the median combined-model risk score. (A) Development cohort; (B) validation cohort. Log-rank tests were used to compare survival between the two risk groups.

Using development-derived tertile cutoffs, three-tier risk stratification showed a stepwise decrease in survival in the development cohort (log-rank P < 0.001, Figure 5). In the external validation cohort, survival differed significantly across the three risk groups (global log-rank P = 0.015), primarily reflecting poorer outcomes in the high-risk group.

**Figure 5.**
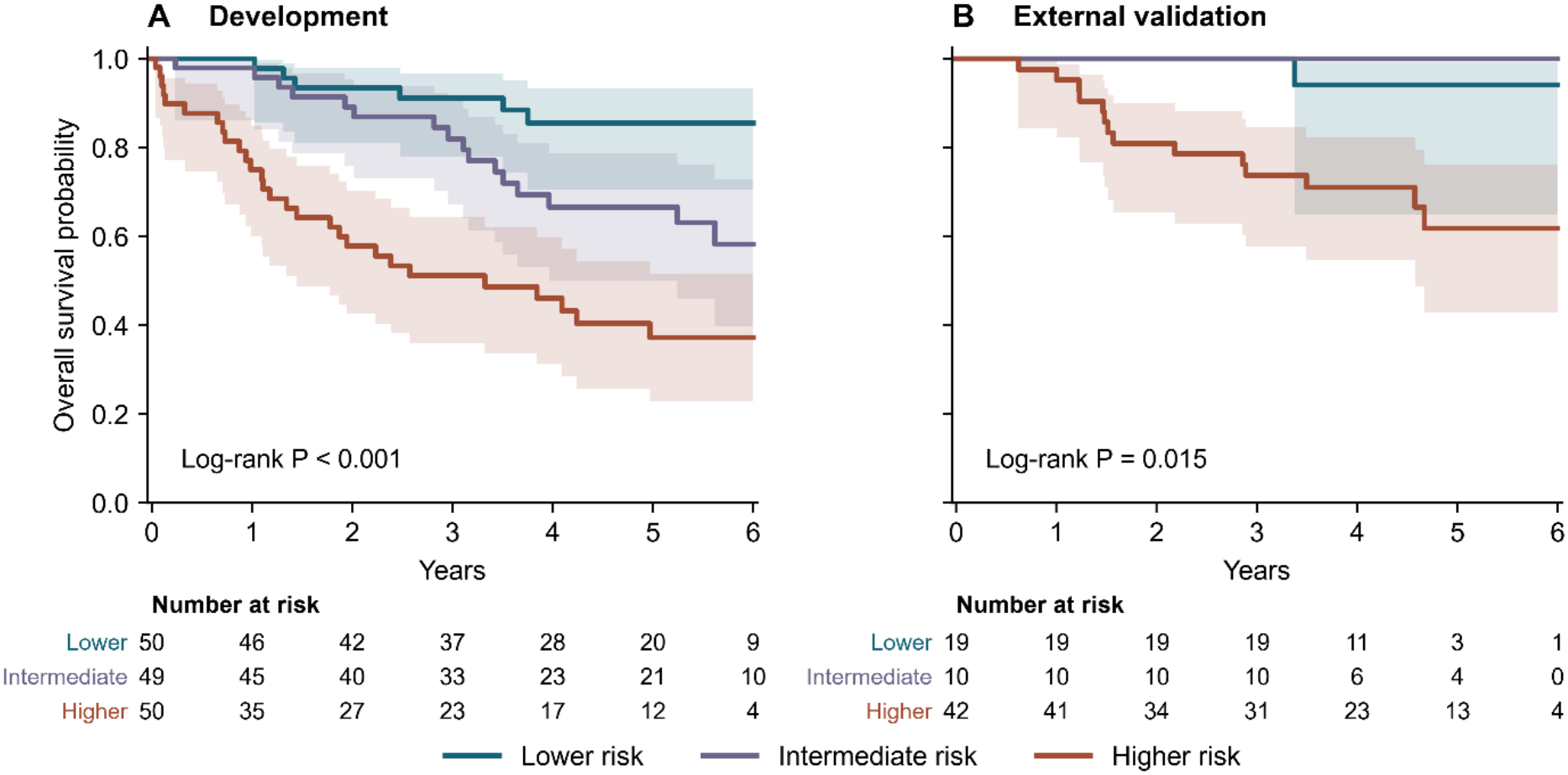
Kaplan–Meier curves for overall survival according to three-tier risk stratification based on tertiles of the combined-model risk score. (A) Development cohort; (B) Validation cohort. Log-rank tests were used to compare survival among the three risk groups.

## DISCUSSION

In this study, we investigated the prognostic relevance of an individualized skeletal metabolic network derived from pretreatment ^18^F-FDG PET/CT in patients undergoing surgical resection for NSCLC. Rather than characterizing skeletal metabolism using regional uptake intensity alone, the proposed approach quantified pairwise differences between voxel-wise uptake distributions across skeletal regions and summarized selected network features into a patient-specific NetScore. After adjustment for age, sex, tumor SUVmax, and pathological T and N stages, higher score remained associated with poorer overall survival in the development cohort. Repeated nested cross-validation showed improved discrimination after addition of NetScore to the clinical-pathological model. In the independent external cohort, the combined model also showed a higher C-index than the clinical-pathological model, although the confidence interval for the incremental difference included zero. These findings suggest that the skeletal metabolic network may provide prognostic information complementary to established clinical-pathological factors, while the magnitude of incremental benefit requires confirmation in larger cohorts.

Conventional PET-based prognostic assessment in NSCLC has primarily focused on tumor metabolic parameters, including SUVmax, metabolic tumor volume, and radiomic features, which mainly characterize the metabolic phenotype of the primary tumor. In contrast, our approach evaluated the distributional relationships among multiple skeletal regions within individual patients. Each network edge represents the JS distance between the voxel-wise ^18^F-FDG uptake distributions of two skeletal regions; therefore, the network does not represent anatomical connectivity or a direct physiological interaction between bones. Instead, it provides an individualized representation of inter-regional skeletal metabolic heterogeneity. This distinction is relevant because patients with similar tumor uptake may nevertheless exhibit different patterns of skeletal metabolism. Given the roles of bone and bone marrow in hematopoiesis, immune regulation, and systemic metabolism [11–14], such differences may reflect aspects of the host metabolic environment that are not captured by tumor-centered PET measures. However, the biological mechanisms underlying these imaging-derived relationships cannot be established from the present data and should not be interpreted as evidence of direct functional coupling between skeletal regions.

Our study should also be distinguished from the recent work of Ronghe et al. [25], which demonstrated prognostic relevance of skeletal FDG metabolic networks in patients with stage IIIB unresectable NSCLC undergoing chemoradiotherapy. In that study, each patient was represented by a metabolic profile comprising SUV measurements from multiple bones, and a population-level network was constructed by connecting patients according to correlations between these profiles. In contrast, the present study constructs a separate network for each individual patient: skeletal regions constitute the nodes, and pairwise JS distances between regional voxel-wise uptake distributions constitute the edges. Thus, an individual patient’s network features and NetScore can be calculated directly from that patient’s PET/CT data without requiring correlations with other patients. The two approaches are therefore complementary rather than directly comparable, and they address different clinical populations and network definitions. Together, these studies support further investigation of skeletal metabolism as a source of systemic information in NSCLC, while the present work specifically examines an individualized, within-patient representation in a surgically treated population. More broadly, this individualized approach aligns with the principles of network medicine, which emphasize relationships among biological components rather than isolated measurements for understanding disease [34].

An important aspect of the present analysis is that the network captures information beyond the average magnitude of skeletal FDG uptake. Mean skeletal uptake summarizes the overall level of skeletal metabolism but does not describe whether uptake distributions differ among anatomical regions, whereas JS-distance features characterize differences in the shape of regional voxel-value distributions. In sensitivity analysis, adding mean skeletal SUVR to the combined model did not improve discrimination, with the cross-validated C-index changing from 0.730 to 0.720 in the development cohort and the external C-index from 0.759 to 0.748. Model fit was also not improved (likelihood-ratio P = 0.603), while the adjusted association between NetScore and OS remained essentially unchanged. These findings suggest that the prognostic information captured by NetScore is not explained solely by the overall magnitude of skeletal FDG uptake. Similarly, the weak correlations of NetScore with tumor SUVmax and pathological T and N stages indicate that the score is not simply a surrogate for tumor metabolic intensity or pathological disease extent.

Several limitations should be acknowledged. First, the retrospective design and limited number of outcome events, particularly in the external validation cohort, reduce the precision of performance estimates. The combined model underestimated 3-year survival in the external cohort (mean predicted survival, 64.7%; observed Kaplan–Meier estimate, 84.5%), limiting its direct application for individual absolute risk prediction without recalibration. A similar discrepancy was observed with the clinical-pathological model alone (mean predicted survival, 61.3%). Differences in patient characteristics, clinical management, and baseline survival between cohorts may have contributed to this calibration shift. Nevertheless, the combined model showed higher discrimination and significant risk stratification in the external cohort, although the incremental improvement in discrimination remained uncertain. Second, PET data were acquired using different scanners and reconstruction protocols across cohorts. Although normalization to the descending aortic blood pool reduces differences in uptake scale, JS-distance features may still be affected by spatial resolution, reconstruction algorithms, image noise, and ROI size. Scanner-specific sensitivity analyses and image-level harmonization were not performed, and the external validation results do not establish scanner invariance of individual network features. Third, the skeletal network was restricted to 14 regions with consistent imaging coverage and acceptable image quality and therefore does not represent the entire skeleton. In addition, although pathological T and N stages were included in the reference model, other potentially relevant prognostic factors, including histological subtype, comorbidities, adjuvant treatments, and additional tumor metabolic parameters, were not uniformly available across cohorts. Larger prospective multicenter studies with harmonized imaging protocols and comprehensive clinical information are needed to confirm the reproducibility, calibration, and incremental prognostic value of the proposed approach.

## CONCLUSION

We developed a prognostic model integrating a pretreatment ^18^F-FDG PET/CT–derived skeletal metabolic NetScore with clinical and tumor PET measures. NetScore was associated with higher discrimination when added to the clinical-pathological model, although the external estimate of incremental discrimination remained imprecise. These findings support further evaluation of skeletal metabolic network analysis as a complementary prognostic biomarker in resected NSCLC.

## DECLARATIONS

### Ethics approval

The study was approved by the Institutional Review Board of Renji Hospital (KY2020-191) and conducted in accordance with the Declaration of Helsinki.

### Consent to participate

The requirement for informed consent was waived because of the retrospective study design.

### Consent for publication

No identifiable patient images or other identifiable personal information are included in this article.

## Acknowledgements

None.

## Data availability

The development cohort is publicly available through TCIA. Data from the external validation cohort are available from the corresponding author on reasonable request, subject to institutional and ethical restrictions.

## Abbreviations

AUC: area under the receiver operating characteristic curve
C-index: concordance index
FDG: fluorodeoxyglucose
HR: hazard ratio
JS: Jensen–Shannon
NSCLC: non–small cell lung cancer
OS: overall survival
PET/CT: positron emission tomography/computed tomography
SUVmax: maximum standardized uptake value

## REFERENCES

1. Bray F, Laversanne M, Sung H, et al. Global cancer statistics 2022: GLOBOCAN estimates of incidence and mortality worldwide for 36 cancers in 185 countries. CA Cancer J Clin. 2024;74:229–263.

2. Araghi M, Mannani R, Safdarian M, et al. Recent advances in non-small cell lung cancer targeted therapy. Mol Cancer. 2023;22:185.

3. Kratzer TB, Bandi P, Freedman ND, et al. Lung cancer statistics, 2023. Cancer. 2024;130:1330–1348.

4. Lin P, Wang H, Zou B, et al. A narrative review of imaging intratumor heterogeneity in non-small cell lung cancer: current advances. Transl Lung Cancer Res. 2025;14:4576–4603.

5. Liu J, Dong M, Sun X, Li W, Xing L, Yu J. Prognostic value of 18F-FDG PET/CT in surgical non-small cell lung cancer: a meta-analysis. PLoS One. 2016;11:e0146195.

6. Zhang H, Wroblewski K, Liao S, et al. Prognostic value of metabolic tumor burden from 18F-FDG PET in surgical patients with non-small-cell lung cancer. Acad Radiol. 2013;20:32–40.

7. Park SY, Cho A, Yu WS, et al. Prognostic value of total lesion glycolysis by 18F-FDG PET/CT in surgically resected stage IA non-small cell lung cancer. J Nucl Med. 2015;56:45–49.

8. Sundar LKS, Hacker M, Beyer T. Whole-body PET imaging: a catalyst for whole-person research? J Nucl Med. 2023;64:197.

9. Sun T, Wang Z, Wu Y, et al. Identifying the individual metabolic abnormities from a systemic perspective using whole-body PET imaging. Eur J Nucl Med Mol Imaging. 2022;49:2994–3004.

10. Allen BM, Hiam KJ, Burnett CE, et al. Systemic dysfunction and plasticity of the immune macroenvironment in cancer models. Nat Med. 2020;26:1125–1134.

11. Donat A, Knapstein PR, Jiang S, et al. Glucose metabolism in osteoblasts in healthy and pathophysiological conditions. Int J Mol Sci. 2021;22:4120.

12. Tsukasaki M, Takayanagi H. Osteoimmunology: evolving concepts in bone-immune interactions in health and disease. Nat Rev Immunol. 2019;19:626–642.

13. Engblom C, Pfirschke C, Zilionis R, et al. Osteoblasts remotely supply lung tumors with cancer-promoting SiglecFhigh neutrophils. Science. 2017;358:eaal5081.

14. Ronghe R, Tavares AAS. The skeleton: an overlooked regulator of systemic glucose metabolism in cancer? Front Oncol. 2024;14:1481241.

15. Tustumi F, Albenda DG, Perrotta FS, et al. Prognostic value of bone marrow uptake using 18F-FDG PET/CT scans in solid neoplasms. J Imaging. 2022;8:297.

16. Nakamoto R, Zaba LC, Liang T, et al. Prognostic value of bone marrow metabolism on pretreatment 18F-FDG PET/CT in patients with metastatic melanoma treated with anti-PD-1 therapy. J Nucl Med. 2021;62:1380–1383.

17. Seban RD, Moya-Plana A, Antonios L, et al. Prognostic 18F-FDG PET biomarkers in metastatic mucosal and cutaneous melanoma treated with immune checkpoint inhibitors targeting PD-1 and CTLA-4. Eur J Nucl Med Mol Imaging. 2020;47:2301–2312.

18. Schwenck J, Schörg B, Fiz F, et al. Cancer immunotherapy is accompanied by distinct metabolic patterns in primary and secondary lymphoid organs observed by non-invasive in vivo 18F-FDG PET. Theranostics. 2020;10:925–937.

19. Geist BK, Guthrie J, Kertesz H, et al. The metabolic organ connectome: a novel approach to measure allostatic load during health-to-disease transition. Med (N Y). 2025;6:100881.

20. Li F, Bai S, Liu Y, et al. Enhancing diagnosis of mild cognitive impairment through brain-heart-gut metabolic networks in whole-body PET imaging. Cell Rep Med. 2026;7:102629.

21. Sun L, Wu Y, Yang J, et al. The brain-white adipose tissue axis may play a crucial role in diabetes mellitus: a metabolic network analysis using total-body PET/CT imaging. Eur J Nucl Med Mol Imaging. 2025;52:5150–5164.

22. Wang M, Jiang J, Yan Z, et al. Individual brain metabolic connectome indicator based on Kullback-Leibler Divergence Similarity Estimation predicts progression from mild cognitive impairment to Alzheimer’s dementia. Eur J Nucl Med Mol Imaging. 2020;47:2753–2764.

23. Chen B, Chen X, Peng L, et al. Metabolic network connectivity disturbances in Parkinson’s disease: a novel imaging biomarker. Cereb Cortex. 2024;34:bhae355.

24. Suchacki KJ, Alcaide-Corral CJ, Nimale S, et al. A systems-level analysis of total-body PET data reveals complex skeletal metabolism networks in vivo. Front Med. 2021;8:740615.

25. Ronghe R, Crespo Gonzalez T, Wimberley C, et al. Innate [18F]fluorodeoxyglucose PET bone networks of lung cancer patients predict survival. Eur J Nucl Med Mol Imaging. 2025;52:4952–4962.

26. Bakr S, Gevaert O, Echegaray S, et al. A radiogenomic dataset of non-small cell lung cancer. Sci Data. 2018;5:180202.

27. Wasserthal J, Breit HC, Meyer MT, et al. TotalSegmentator: robust segmentation of 104 anatomic structures in CT images. Radiol Artif Intell. 2023;5:e230024.

28. van den Hoff J, Oehme L, Schramm G, et al. The PET-derived tumor-to-blood standard uptake ratio (SUR) is superior to tumor SUV as a surrogate parameter of the metabolic rate of FDG. EJNMMI Res. 2013;3:77.

29. Maus J, Hofheinz F, Apostolova I, et al. Monitoring scanner calibration using the image-derived arterial blood SUV in whole-body FDG-PET. EJNMMI Res. 2018;8:38.

30. Pires M, Gutschmayer S, Bergalla E, et al. Fully Automated Segmentation of [18F]FDG and [68Ga]/[18F]PSMA PET/CT Images via Data-Centric Deep Learning. J Nucl Med. 2026;67(11):1843–1852.

31. Boellaard R, Delgado-Bolton R, Oyen WJG, et al. FDG PET/CT: EANM procedure guidelines for tumour imaging: version 2.0. Eur J Nucl Med Mol Imaging. 2015;42:328–354.

32. Lin J. Divergence measures based on the Shannon entropy. IEEE Trans Inf Theory. 1991;37:145–151.

33. Endres DM, Schindelin JE. A new metric for probability distributions. IEEE Trans Inf Theory. 2003;49:1858–1860.

34. Altucci L, Badimon L, Balligand JL, et al. Artificial intelligence and network medicine: path to precision medicine. NEJM AI. 2025;2:AIra2401229.

